# Pretrained AI cell mapping in gastric intestinal metaplasia

**DOI:** 10.64898/2026.12.10.26370180

**Authors:** Gayathri Kini, Shilpa Venkataraman, Osman Yilmaz, Vikram Deshpande, Monika Vyas

## Abstract

**Background:** Pretrained cell-segmentation and expression-prediction models are increasingly applied to routine H&E slides, but their reliability in gastric intestinal metaplasia (IM), a precursor of gastric adenocarcinoma, is untested. We asked what these models measure in gastric IM, and where they fail.

**Methods:** 27 de-identified H&E whole-slide images (23 cases; complete IM, incomplete IM, and dysplasia/adenocarcinoma) scanned at 40x (0.23 microns per pixel (MPP)) were processed without retraining with CellViT++ (nuclear segmentation and classification), STPath (expression inferred from foundation-model tile embeddings) and GigaTIME (virtual multiplex immunofluorescence). A GI pathologist annotated IM by subtype on one level per biopsy. Questions, readouts and decision rules were written down before computing, with two dated amendments made before any outcome was seen. Analyses added later (computed lamina propria, gland architecture, dysplasia grade) were also specified before computing and are reported as second looks. The pathologist audited 102 randomly sampled CellViT plasma-cell calls blind to the model label.

**Results:** 25 slides yielded 10.8 million nuclei; repeatability of nuclear features across tissue levels was high (ICC 0.91 for eccentricity, 0.87 for nuclear alignment). Only 38% of plasma-cell calls were correct (95% CI 29 - 48%); most errors were chief cells with crushed cytoplasm. Region-level IM subtype matched the slide-level diagnosis in 6 of 11 IM-only cases. Within patients (7 cases with both subtypes), complete and incomplete IM did not differ in nuclear eccentricity or alignment; intraepithelial mononuclear cells were lower in incomplete IM in all 7 cases (median −2.0 per 100 epithelial nuclei), a secondary finding. IM epithelium did not differ between patients with and without dysplasia, and neither did immune-cell density in computed lamina propria next to IM. In second looks, IM glands in patients with dysplasia were more closely spaced (40 vs 49 microns; Cliff’s δ −0.92) and less regular, and HGD nuclei were less aligned than LGD in all 4 patients with both grades, the direction seen in Barrett’s esophagus. STPath lineage predictions depended on the organ token supplied, and GigaTIME’s immune channels failed a pre-set localisation check.

**Conclusions:** Pretrained nuclear segmentation measures IM epithelium reproducibly at native 40x, and nuclear and gland architecture carry candidate signals worth testing. Immune-cell classification, inferred expression and virtual staining are not reliable in gastric mucosa without tissue-specific ground truth. Region-level heterogeneity of IM subtype and the specific failure modes identified here define what a validated, spatially resolved preventive-pathology approach to gastric precursors must measure directly.

## Introduction

Gastric intestinal metaplasia (IM) is the recognized precursor field of intestinal-type gastric adenocarcinoma, yet most patients with IM never progress [1, 2]. Histologic subtyping into complete and incomplete IM adds risk information, with incomplete IM associated with higher cancer risk in several cohorts and guidelines [3–7]. Subtyping is subjective, IM is focal and often mixed within a biopsy, and the immune and stromal microenvironment of IM is not assessed in routine practice. Molecular profiling shows that high-risk IM carries measurable signal: a 26-gene spatial transcriptomic signature maps to metaplastic glands in OLGIM III–IV mucosa and rises along Correa’s cascade [8], but such assays remain costly and have so far been applied to few patients.

Pretrained computational pathology models offer a way to measure these tissues at scale from routine H&E. Nuclear segmentation and classification models such as CellViT++ map every nucleus on a whole slide [9, 10], and spatial transcriptomics predictors such as STPath infer gene expression from foundation-model tile embeddings such as GigaPath [11, 12], and virtual multiplex models such as GigaTIME predict immunofluorescence-like protein maps from H&E [13]. Their outputs are increasingly used as biological readouts. How accurate they are in gastric mucosa, where chief cells, parietal cells, mucous glands and dense inflammation differ from the tissues these models were trained on, has not been measured.

We ran a whole-slide pilot in gastric IM with three aims: (1) test whether pretrained models run reliably and reproducibly on routine 40× gastric biopsies; (2) test pre-specified differences between complete and incomplete IM and between IM in patients with and without dysplasia; and (3) measure, against a pathologist’s blind review, where the models’ cell calls and inferred expression fail. The study is the gastric arm of a preventive-pathology programme aimed at measuring precursor fields directly, before dysplasia is visible.

## Methods

### Cohort and de-identification

The pilot included 27 H&E slides from 23 cases: complete IM (6 slides, 6 cases), incomplete IM (6 slides, 5 cases) and dysplasia/adenocarcinoma (15 slides, 12 cases), categorized from the sign-out diagnosis. Slides were scanned on a Hamamatsu scanner (Nanozoomer S540) at 40× (0.2296 μm/px). Each NDPI file was de-identified before transfer to the cloud: the slide-label (macro) image was unlinked and zeroed, date and label tags were blanked, and each file was checked for absence of accession text and for unchanged tissue pixels. The re-identification key stayed outside the cloud environment. The study was approved by the institutional review board.

### Annotation

A GI pathologist annotated one representative level per biopsy in QuPath [15], chosen by tissue completeness before close review. Within that level, every IM focus was outlined and typed as IM_complete, IM_incomplete, or IM_mixed (complete and incomplete intermixed). Foveolar epithelium, oxyntic glands, deep mucous glands, lamina propria, dysplasia (LGD, HGD), carcinoma and pathologist-identified plasma-cell-rich foci were outlined where present. Closed polylines were converted to polygons; nine with closure gaps of 5–11% of perimeter were flagged and retained.

### Models (no retraining)

- **CellViT++** (CellViT-Inference v1.0.9; SAM-H encoder; Lizard taxonomy [14]: epithelial, lymphocyte, plasma, eosinophil, neutrophil, connective) was run on whole slides at native 40× resolution on one NVIDIA L40S GPU.
- **GigaPath** tile embeddings (112 μm tiles, 224 px) were computed for all processed slides, and
- **STPath** predicted expression for ∼39,000 genes per tile with organ token ‘stomach’.
- **GigaTIME** (Hugging Face prov-gigatime/GigaTIME; Apache-2.0, research use) predicts 21 virtual immunofluorescence channels from H&E, including CK, CD3, CD8, CD20, CD68, CD138 and Ki67; it has no CD45 or FOXP3 channel.

### Readouts

- Epithelial nuclear eccentricity (median per region) and nuclear alignment S (local orientation order of neighbouring epithelial nuclear long axes; definition fixed in the analysis specification [cite supplement]).
- Intraepithelial mononuclear cells per 100 epithelial nuclei. After Amendment 1, lymphocyte and plasma calls were merged into one mononuclear class.
- Contact of epithelium with mononuclear and connective-tissue nuclei on a Delaunay graph (edges ≤ 30 μm), as observed/expected ratios; connective contact served as a geometry control.
- Immune density in lamina propria within 100 μm of IM.

### Pre-specification and amendments

Questions, readouts, groups, unit of analysis and decision rules were written in a specification file and logged in an analysis ledger before any value was computed. Two amendments were made before any outcome was seen:

1. **Amendment 1 (5 Dec 2026):** after the pathologist’s review of the first slide found plasma cells over-called, lymphocyte and plasma calls were merged for immune readouts, and a blinded plasma-call audit was added.
2. **Amendment 2 (6 Dec 2026):** after annotation showed region-level subtype often differed from the slide diagnosis, the primary Q1 comparison became within-patient, and IM_mixed was grouped with incomplete IM.

**Q1 (primary):** complete vs incomplete IM within patient (cases with both). **Q1 secondary:** between-case comparison. **Q1 sensitivity:** pure incomplete IM only. **Q2 (secondary):** IM in dysplasia cases vs IM-only cases.

### Second looks

Analyses added after the pre-specified results were known were specified in writing and logged in the ledger before computing, and are labelled second looks throughout.

- **Computed lamina propria**. Lamina propria next to IM was rarely outlined, so it was computed as tissue minus the epithelial compartment (CellViT epithelial nuclei dilated by about 4 μm, gaps ≤ 8 μm closed, holes < 200 μm^2^ filled), minus other outlined structures including deep mucous glands, within 100 μm of IM. Gland lumens enclosed by epithelium were counted as lamina propria area in the main definition and excluded in a sensitivity version. It was validated against the pathologist’s lamina propria outlines and reviewed visually.
- **Gland architecture**. Glands were segmented from the epithelial mask by watershed and reviewed by the pathologist. Readouts were gland spacing (median nearest-neighbour distance between gland centres), density, circularity, solidity and epithelial thickness, compared between IM in dysplasia and IM-only cases and between complete and incomplete IM.
- **GigaTIME**. The model was run on native 512-px tiles and on tiles resampled to 0.5 μm/px, because its training resolution is not documented. Pre-set sanity rules (Results) had to pass before any comparison; if neither version passed, the analysis stopped. A CD138 plausibility check was added after the stop and is descriptive.
- **Dysplasia grade**. HGD vs LGD epithelial nuclei were compared with the Q1 code unchanged, to test the direction seen in a companion Barrett’s pilot (HGD rounder and less aligned). A small-sample rule fixed before computing reported only per-case values if either grade had fewer than 3 cases, and labelled estimates from 3–4 cases unstable.

### Statistics

The case was the unit of analysis. Within-patient results are reported as the median paired difference, the number of cases in each direction, and a case-bootstrap 95% CI. Between-case results are reported as Cliff’s δ with a case-bootstrap 95% CI (5,000 resamples). No p-values were computed; all 22 pre-specified comparisons and every second-look comparison are reported in the ledger. Repeatability across tissue levels was estimated as ICC(1) over fragment groups.

### Plasma-call audit and STPath checks

102 CellViT plasma calls (34 on each of three randomly chosen slides) were shown to the pathologist as shuffled image crops without model labels, and labelled plasma, lymphocyte, stromal, epithelial, or other/can’t tell. Positive predictive value is reported with Wilson 95% CIs. For STPath, a pre-set validity rule required per-tile Spearman ρ ≥ 0.3 between a predicted marker gene and the matching CellViT cell count in ≥ 70% of slides.

## Results

### Processing and repeatability

CellViT++ processed 25 of 27 slides, segmenting 10.8 million nuclei with no rescaling at native 40×. One slide failed twice on memory, and a second slide from the same lesion was skipped by rule, so all 23 cases were represented. Memory use scaled with cell count, not slide area: the most inflamed slide (2.19 million cells) peaked at 59.3 GB of 62 GB RAM. The pathologist judged epithelial segmentation adequate for both foveolar and IM epithelium. Across tissue levels, repeatability was high: ICC 0.90 for eccentricity and 0.85 for nuclear alignment over proposed fragment groups, and 0.97 and 0.99 on the one pathologist-confirmed slide. On biopsy groups re-derived from the pathologist’s level counts (60 groups, 296 tissue pieces), ICC was 0.91 for eccentricity and 0.87 for alignment, and the five gland readouts ranged from 0.46 (spacing) to 0.82 (epithelial thickness).

### Plasma-cell classification audit

CellViT plasma calls were correct in 39 of 102 cases (PPV 38.2%, Wilson 95% CI 29.4–47.9%). Errors were epithelial nuclei (62%), stromal cells (19%), lymphocytes (11%) and other (8%). The pathologist identified most epithelial errors as chief cells with crushed cytoplasm.

| Slide | Plasma | Epithelial | Stromal | Lymphocyte | Other | PPV (95% CI) |
|---|---|---|---|---|---|---|
| IM case A | 19 | 11 | 2 | 1 | 1 | 55.9% (39.5–71.1) |
| Signet-ring carcinoma | 3 | 19 | 6 | 3 | 3 | 8.8% (3.0–23.0) |
| IM case B | 17 | 9 | 4 | 3 | 1 | 50.0% (34.1–65.9) |
| All | 39 | 39 | 12 | 7 | 5 | 38.2% (29.4–47.9) |

Inside pathologist-outlined plasma-cell-rich foci, a larger share of non-epithelial cells was called plasma (56–83%) than in other lamina propria on the same slide (23–35%), in all 5 slides with such foci. The pre-set density check was evaluable on only one slide (1.8-fold higher).

### Subtype heterogeneity

Region-level IM subtype matched the slide-level diagnosis in 6 of 11 IM-only cases. Four cases contained both subtypes, and one case diagnosed as incomplete IM had only complete IM in the annotated level.

### Q1: complete vs incomplete IM

Within patient (7 cases), nuclear eccentricity and alignment did not differ: paired differences were +0.020 (95% CI −0.010 to 0.049) and +0.023 (−0.068 to 0.195), with 4 cases in one direction and 3 in the other for each. Alignment varied widely within cases. The between-case comparison (4 vs 6 cases) and the pure-incomplete sensitivity analysis (5 cases) also showed no difference.

Among secondary readouts, intraepithelial mononuclear cells were lower in incomplete IM in all 7 cases (median −2.04 per 100 epithelial nuclei; 95% CI −5.17 to −0.75). The direction held in 6 of 7 cases when only lymphocytes were counted. Epithelium-to-mononuclear contact was lower in incomplete IM in 6 of 7 cases, but it was not interpretable under the pre-set rule, because the connective-tissue (geometry) control shifted as much in 3 cases. In computed lamina propria (second look), the mononuclear share of cells next to incomplete IM was lower in 5 of 7 cases (95% CI −0.088 to +0.0003).

| Case | Eccentricity, complete / incomplete | Alignment S, complete / incomplete | IEL per 100, complete / incomplete |
|---|---|---|---|
| 1 | 0.819 / 0.782 | 0.766 / 0.547 | 8.5 / 6.4 |
| 2 | 0.799 / 0.789 | 0.522 / 0.454 | 15.6 / 10.1 |
| 3 | 0.765 / 0.796 | 0.404 / 0.464 | 13.1 / 13.0 |
| 4 | 0.780 / 0.836 | 0.352 / 0.748 | 13.0 / 11.2 |
| 5 | 0.817 / 0.809 | 0.445 / 0.468 | 12.0 / 9.4 |
| 6 | 0.779 / 0.799 | 0.485 / 0.437 | 16.2 / 15.5 |
| 7 | 0.788 / 0.838 | 0.446 / 0.641 | 12.2 / 7.1 |

### Q2: IM in dysplasia vs IM-only cases

The pre-specified Q2 readout, mononuclear density in pathologist-outlined lamina propria within 100 μm of IM, could not be estimated: only one case had outlined lamina propria meeting the pre-set size rule. IM epithelial readouts did not differ between 6 dysplasia cases and 11 IM-only cases (eccentricity δ 0.06, 95% CI −0.55 to 0.64; alignment δ 0.36, −0.21 to 0.88), and neither did intraepithelial lymphocytes. In a second look using computed lamina propria, which contained a median 98.5% of the pathologist’s own lamina propria outlines, mononuclear density within 100 μm of IM was the same in both groups (3,888 vs 3,926/mm^2^; δ −0.09, 95% CI −0.73 to 0.59; 4 vs 11 evaluable cases), in every sensitivity version.

### Second look: gland architecture

Gland tracing passed pathologist review. IM glands in patients with dysplasia were more closely spaced than in IM-only patients (median spacing 40 vs 49 μm; δ −0.92, 95% CI −1.00 to −0.64; 5 vs 10 cases) and less regular in outline (solidity δ −0.80), and fewer had a visible lumen (18% vs 32%). Gland density was confounded by outline size and is not interpreted. Complete and incomplete IM showed no architectural difference. These were the only 3 of 10 gland comparisons whose CIs excluded zero, and density is not interpreted. Including GIM-007 (excluded by the pathologist because its IM outline was area-level) kept spacing and solidity in the same direction (δ −0.90 and −0.60). Spacing was only weakly related to outline size (region-level ρ 0.20), unlike density (ρ −0.64), and adjusting for incomplete IM did not change the direction. Two observations limit the reading: detected glands in dysplasia cases were also smaller (median 938 vs 1,150 μm^2^) with fewer lumens, which fits either real crowding or more frequent splitting of glands by the segmenter; and IM in dysplasia cases lies next to the lesion, so crowding may be local. IM more than 500 μm from dysplasia was not analysed separately. Spacing was the least repeatable gland readout (ICC 0.46).

### Second look: dysplasia grade

Four cases had HGD and six had LGD, and all four HGD cases also had LGD, so every estimate is unstable under the pre-set rule. Within these four patients, HGD nuclei were less aligned than LGD in all four (median paired difference −0.076, 95% CI −0.187 to −0.004) and rounder in three, by at most 0.019 (median −0.010, −0.019 to 0.011). With four pairs, a CI that excludes zero means only that all four differences share a sign. Between cases, both readouts pointed the same way (δ −0.42 each, 95% CI −1.00 to 0.33), unchanged when GIM-007 was added. Within the pairs, HGD nuclei were also larger and denser in all four. IM in the same cases fell between LGD and HGD on both readouts. The single evaluable carcinoma (signet-ring/diffuse type) had markedly rounder, less aligned nuclei (eccentricity 0.70, alignment 0.23) and is reported descriptively.

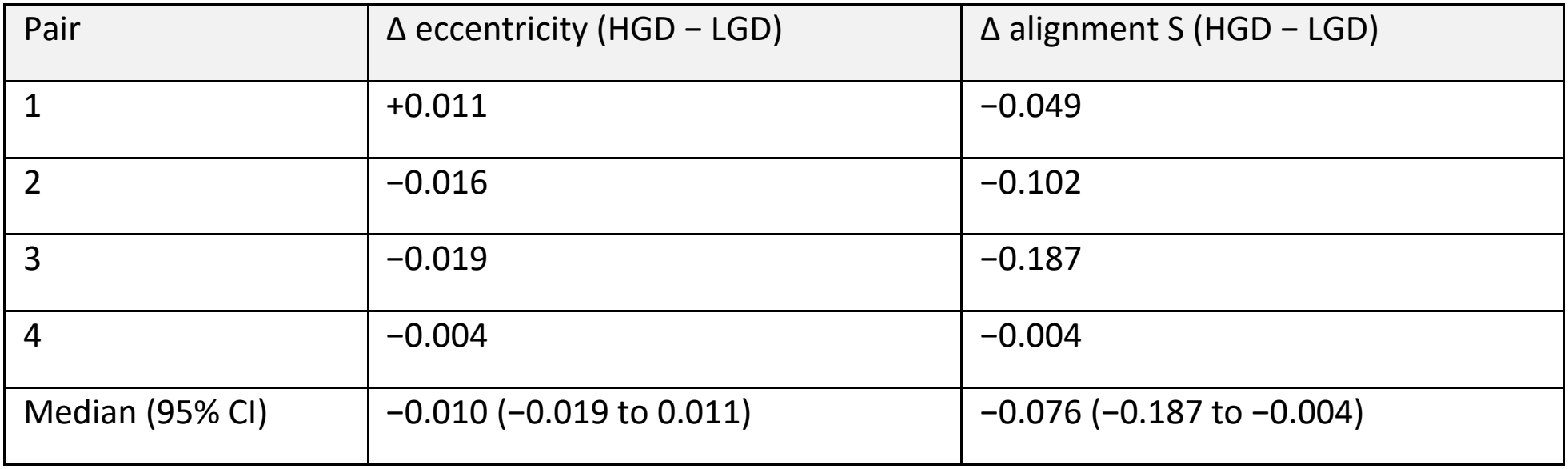

| Pair | Δ eccentricity (HGD − LGD) | Δ alignment S (HGD − LGD) |
|---|---|---|
| 1 | +0.011 | −0.049 |
| 2 | −0.016 | −0.102 |
| 3 | −0.019 | −0.187 |
| 4 | −0.004 | −0.004 |
| Median (95% CI) | −0.010 (−0.019 to 0.011) | −0.076 (−0.187 to −0.004) |

### STPath

On the feasibility slide, the share of tiles predicted more intestinal than foveolar was 17–20% with the ‘stomach’ organ token and 75–90% with ‘colon’ or ‘bowel’. Intestinal and foveolar scores rose together (r 0.39–0.64), and the oxyntic score fell as epithelial content rose (r −0.5). Across 24 slides, predicted immune genes tracked CellViT mononuclear counts weakly: PTPRC passed in 75% of slides (median ρ 0.40), JCHAIN 71% (0.38), IGHA1 75% (0.37), and CD3E 38% (0.24). Stromal genes passed (COL1A1 71%, ρ 0.40; DCN 88%, ρ 0.48). STPath outputs were not used for Q1 or Q2.

### GigaTIME

GigaTIME was run on 18 slides, natively and resampled to 0.5 μm/px. Pre-set sanity rules required, in at least 90% of slides, virtual CK higher in IM epithelium than in computed lamina propria (S1) and a CD3 + CD20 + CD68 composite higher in lamina propria than in IM epithelium (S2), plus a positive median tile-level correlation with CellViT counts (S3). S1 passed in both versions (15 of 16 eligible slides) and S3 passed (native median ρ 0.36 and 0.41). S2 failed: 14 of 16 slides natively (87.5%) and 7 of 16 at 0.5 μm/px, where the immune composite was implausibly high inside epithelium. By the pre-set rule, no group comparison was run.

In a descriptive second look, virtual CD138 was marginally higher in plasma-cell-rich foci than in oxyntic and mucous glands (median 0.239 vs 0.206 vs 0.209) but not consistently slide by slide: it was lower than ordinary lamina propria on 2 of 4 slides, and as high or higher in some IM epithelium and mucous glands. Epithelial CD138 (syndecan-1) is real biology, so this does not show that the channel tracks plasma cells. Virtual CK was highest in IM epithelium on every slide but stayed at lamina propria levels in oxyntic and deep mucous glands.

## Discussion

Pretrained nuclear segmentation measures gastric IM epithelium reproducibly at native 40×, but its immune-cell classes and model-inferred expression are not reliable in gastric mucosa without tissue-specific ground truth. We see three implications.

### What the models can measure

Epithelial nuclear features were highly repeatable across tissue levels (ICC 0.85–0.99). In a companion Barrett’s esophagus pilot scanned at 20×, repeatability for the same features was lower [companion work, unpublished]; native-resolution scanning may matter for morphometric endpoints. Nuclear shape and alignment did not separate complete from incomplete IM within patients. These features capture nuclear atypia, and complete and incomplete IM differ mainly in cell composition and mucin phenotype rather than nuclear atypia, so this negative result is plausible. Dysplasia grade behaved differently: HGD nuclei were less aligned than LGD in all four gastric patients with both grades, the direction seen in Barrett’s. With four cases this is consistency of direction across organs, not replication.

### Where they fail, and why

Fewer than four in ten plasma-cell calls were correct, and most errors were epithelial nuclei, chiefly chief cells whose crushed basophilic cytoplasm resembles a plasma cell. On a signet-ring carcinoma slide the classifier failed almost completely. These are tissue-specific failure modes that a generic accuracy figure would not reveal. Any immune readout built on these classes, including spatial contact statistics, inherits the error. STPath’s lineage calls depended on the organ token supplied, and its predicted immune genes tracked image-derived cell counts only weakly. Both inputs are derived from the same H&E, so even this agreement is not independent validation. GigaTIME’s virtual CK found IM epithelium but missed deep gastric glands, its immune composite fell short of a basic localisation rule, and its CD138 channel did not separate plasma-cell-rich lamina propria from glands.

### Implications for preventive pathology

IM subtype varied within biopsies, and the slide-level diagnosis matched region-level typing in only about half of IM-only cases. A risk tool built on slide labels would inherit that mismatch. The one consistent secondary signal, fewer intraepithelial mononuclear cells in incomplete IM within patients, is a testable hypothesis for immunohistochemistry (CD3), not a finding. Lamina propria computed from the epithelial mask reproduced the pathologist’s outlines and made the microenvironment comparison feasible without exhaustive annotation; it showed no difference in immune density next to IM between patients with and without dysplasia. The one architectural lead, more crowded and less regular IM glands in patients with dysplasia, could reflect a field effect, proximity to the lesion, or more frequent splitting of glands by a segmenter built from nuclear positions.

Separating these needs manual gland outlines and IM sampled away from the lesion. The next step is measured ground truth (IHC and spatial transcriptomics) on these annotated regions, used both to answer the biological questions and to fine-tune and validate the H&E models.

### Limitations

This is a small single-institution pilot: 7 cases for the within-patient primary analysis and 4– 11 per group elsewhere. Slide categories come from part-level sign-out diagnoses, and only one level per biopsy was annotated. Repeatability was estimated on whole tissue pieces that mix epithelial types, not on IM alone. Gland outlines were derived from nuclear positions and were not validated against manual outlines. CellViT has no macrophage class. Bootstrap intervals with this few cases are optimistic, and 22 pre-specified comparisons plus second looks were run without correction. Second looks were chosen after earlier results were known; the dysplasia-grade analysis was chosen because Barrett’s had shown an effect. All results except the pre-specified primary are hypothesis-generating.

## Data Availability

All data produced in the present study are available upon reasonable request to the authors

## Declarations, figures and open items

### Ethics

Protocol 2025P000255; consent waiver for retrospective de-identified slides.

### Data and code availability

after final publication.

### Use of AI tools

analysis code and draft text were produced with AI assistance under the author’s direction; all analyses were specified, reviewed and interpreted by the author.

## Figure legends

**Figure 1.**
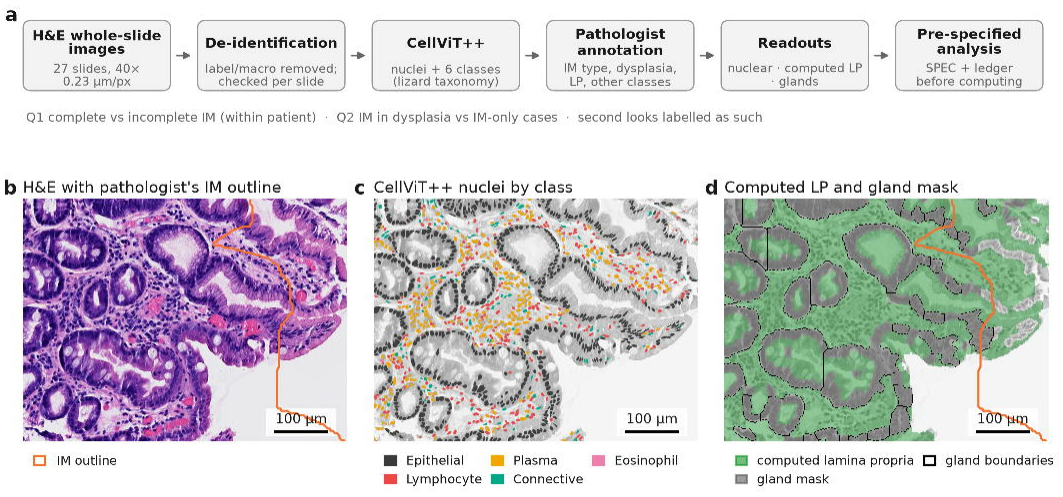
Workflow and an example region. (a) Workflow: 27 H&E whole-slide images (40×, 0.23 μm/px) were de-identified, processed with CellViT++ (Lizard taxonomy, six classes) and annotated by a pathologist; readouts and decision rules were written in a specification and ledger before computing, and later analyses are labelled second looks. (b–d) A 600 × 450 μm region of IM read at native resolution. (b) H&E with the pathologist’s IM outline (orange). (c) CellViT++ nuclei coloured by predicted class; no neutrophils were present in this field. (d) Computed lamina propria (green; tissue minus the epithelial compartment and other annotated compartments, within 100 μm of IM, gland lumens included) and the gland mask (grey; black lines, gland boundaries from watershed splitting). Scale bars, 100 μm.

**Figure 2.**
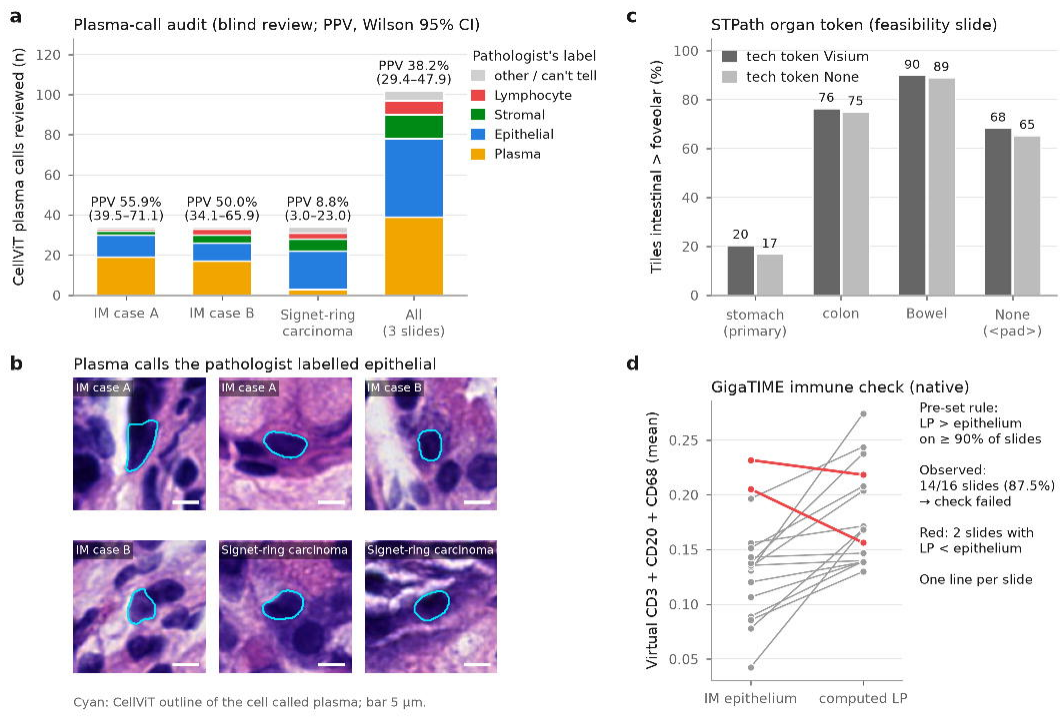
Where the models fail. (a) Blind pathologist review of 102 CellViT++ plasma-cell calls (34 on each of 3 randomly chosen slides). Bars show the pathologist’s label; positive predictive value (PPV) with Wilson 95% CI above each bar. (b) Six calls labelled epithelial by the pathologist, chosen by a rule fixed before viewing (the two lowest gallery numbers per slide). 25 × 25 μm fields; cyan, CellViT++ outline (added for the figure; the pathologist reviewed crops without outlines). Bar, 5 μm. Chief-cell type was the pathologist’s overall impression and was not recorded per cell. (c) STPath on one slide (954 tiles, identical H&E in every run): percentage of tiles whose predicted intestinal score exceeded the foveolar score, by organ token and technology token. (d) GigaTIME pre-set immune check at native resolution: virtual CD3 + CD20 + CD68 composite in IM epithelium and computed lamina propria, one line per slide (16 eligible slides). The rule required lamina propria > epithelium on ≥ 90% of slides; it held on 14 of 16 (87.5%), so no GigaTIME comparison was run. Red, the two failing slides.

**Figure 3.**
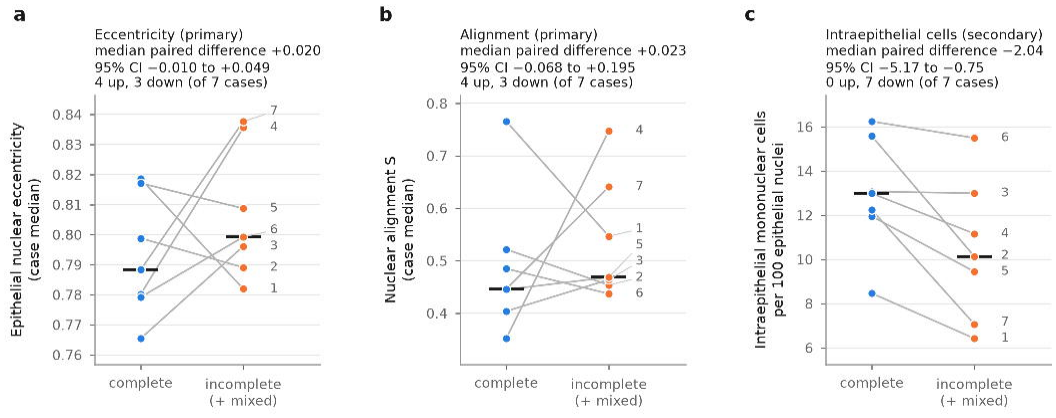
Q1: complete vs incomplete IM within patient (7 cases). Case medians in complete IM (blue) and incomplete IM (orange; incomplete and mixed) joined by a line; numbers are case labels 1–7 as in the Results table; black bars, group medians. (a) Nuclear eccentricity (primary): median paired difference (incomplete − complete) +0.020 (95% case-bootstrap CI −0.010 to 0.049); 4 up, 3 down. (b) Nuclear alignment S (primary): +0.023 (−0.068 to 0.195); 4 up, 3 down. (c) Intraepithelial mononuclear cells per 100 epithelial nuclei (secondary): −2.04 (−5.17 to −0.75); 7 of 7 down. Mononuclear = lymphocyte + plasma calls (Amendment 1); plasma calls had a PPV of 38% (Figure 2a). With 7 cases, CIs should be read alongside the direction counts.

**Figure 4.**
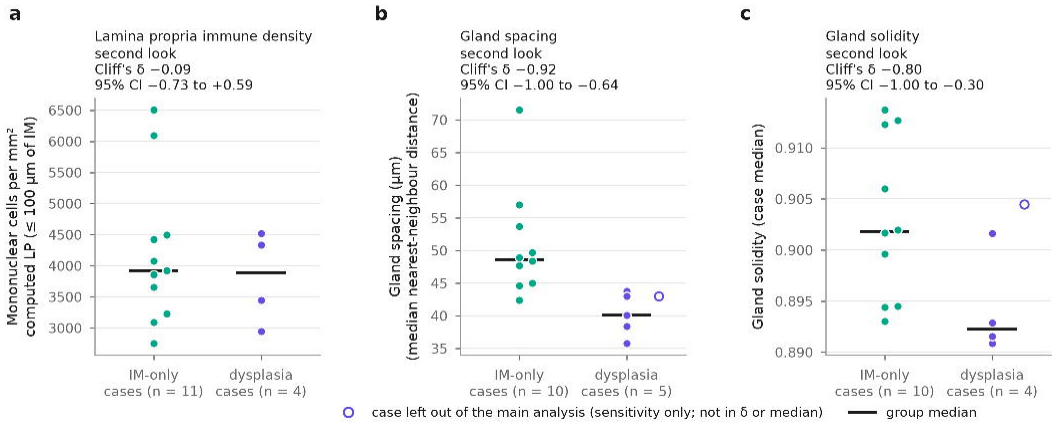
IM in dysplasia cases vs IM-only cases (second look). Points are cases; black bars, group medians; Cliff’s δ (positive = higher in dysplasia cases) with case-bootstrap 95% CI. (a) Mononuclear cells per mm^2^ of computed lamina propria within 100 μm of IM: 4 vs 11 cases, δ −0.09 (−0.73 to 0.59); one dysplasia case had too little computed lamina propria to estimate. (b) Gland spacing (median nearest-neighbour distance between gland centres): 5 vs 10 cases, δ −0.92 (−1.00 to −0.64). (c) Gland solidity: 4 vs 10 cases, δ −0.80 (−1.00 to −0.30). Open marker, the case excluded by the pathologist because its IM was outlined at area level; shown for sensitivity, not included in δ or medians. Spacing was only weakly related to outline size (region-level ρ 0.20). Detected glands in dysplasia cases were also smaller with fewer lumens, consistent with crowding or with more frequent splitting by the segmenter. Level-to-level ICC: spacing 0.46, solidity 0.70.

**Figure 5.**
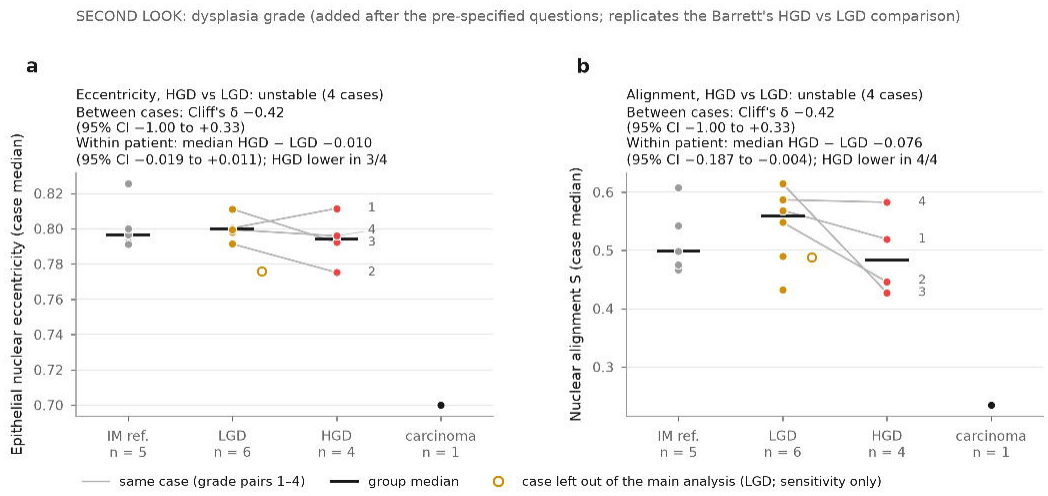
Dysplasia grade (second look). Case medians of nuclear eccentricity (a) and alignment S (b) in IM (reference; IM in the same dysplasia cases), LGD, HGD and carcinoma. Grey lines join LGD and HGD in the same case (pairs 1–4); black bars, group medians (groups with ≥ 2 cases). Between cases, HGD vs LGD: δ −0.42 (−1.00 to 0.33) for both readouts. Within patient, median HGD − LGD: eccentricity −0.010 (−0.019 to 0.011), lower in 3 of 4; alignment −0.076 (−0.187 to −0.004), lower in 4 of 4. All estimates are unstable under the pre-set small-sample rule (4 HGD cases, all also contributing LGD). The single evaluable carcinoma is signet-ring/diffuse type. Open marker, the excluded case (LGD; sensitivity only). Added after the pre-specified questions to test the direction seen in Barrett’s (HGD lower); cohorts are not pooled.

